# Galectin-3-positive glial cell-specific extracellular vesicles distinguish mild cognitive impairment

**DOI:** 10.64898/2026.12.16.26370679

**Authors:** Jeng-liang D. Wu, Jodi D. Edwards, Manuel Montero-Odasso, Shawn N. Whitehead

## Abstract

**INTRODUCTION:** Galectin-3 (GAL3) is a potential biomarker for the early detection of mild cognitive impairment (MCI). However, current methods for quantifying GAL3 in circulating blood lack the specificity required to accurately discriminate different clinical classifications of cognition.

**METHODS:** We developed a nanoscale flow cytometry (nFC)-based assay of extracellular vesicles (EVs) to quantify GAL3^+^ microglial and astrocytic EVs (MEVs and AEVs) in blood plasma. Using EV concentration and light scatter as a proxy for EV size and complexity, we than used multivariate logistic regression to test whether these parameters could accurately distinguish patients with MCI (n=24) from cognitively unimpaired controls (CU, n=31).

**RESULTS:** Cross-sectionally, GAL3^+^ MEV concentration was decreased in MCI compared to CU. GAL3^+^ MEV short- and long-angle light scatter (SALS and LALS) increased in MCI compared to CU. Across the entire cohort, both GAL3^+^ MEVs and AEVs positively correlated with cognitive test scores. GAL3^+^ MEV and AEV concentration, relative phenotype abundance, and SALS distinguished MCI from CU in multivariate logistic regression models. In age- and sex-adjusted models (receiver operating characteristic curve-area under the curve [ROC-AUC] 0.780 for age and sex alone), the best single predictor was GAL3^+^ MEVs/µl (ROC-AUC 0.851); adding GAL3^+^ AEVs/µl and the corresponding median SALS values yielded an ROC-AUC estimate of 0.875.

**DISCUSSION:** EV concentration and light scatter discriminated MCI from CU participants, further research into GAL3+ glial cell-specific EVs and their light scatter as clinically accessible candidate biomarkers. Validation of these parameters in larger, independent cohorts in comparison to established plasma AD biomarkers is warranted.

**CLINICAL TRIAL REGISTRY:** ClinicalTrials.gov, NCT03020381

**RESEARCH IN CONTEXT:** *Systematic review:* The authors reviewed the literature using traditional (e.g., PubMed) sources alongside conference abstracts and presentations. There is growing interest in galectin-3 (GAL3) as a novel biomarker for detecting mild cognitive impairment (MCI) and early Alzheimer’s Disease, but current methods of assessing GAL3 lack anatomical or cell specificity. Extracellular vesicles (EVs) have potential as cell-specific biomarkers. **Interpretation:** Nanoscale flow cytometry (nFC) can quantify astrocyte- and microglia-specific EVs containing GAL3 in MCI blood samples. Combinations of glial cell-specific EV concentration and novel light scatter metrics distinguished MCI samples from cognitively healthy controls.

*Future directions:* nFC–based measurements of EVs offer cell specificity and light scatter metrics not possible with traditional fluid biomarkers. Validating their biological relevance and comparing their utility as MCI biomarkers against “gold standard biomarkers” (amyloid and tau levels in cerebrospinal fluid or plasma) in larger patient populations is a promising direction for clinical diagnostic tools for MCI.

**HIGHLIGHTS:**

- Galectin-3 (GAL3) is a promising biomarker for mild cognitive impairment (MCI).
- Methods are lacking for accessible anatomical or cell-specific quantification of GAL3.
- Nanoflow cytometry can detect glia-specific extracellular vesicles (EVs) containing GAL3 in MCI blood samples.
- EV light scatter is presented as a novel biomarker metric.
- GAL3^+^ glial EV metrics accurately distinguish MCI samples from healthy controls.

## 1 INTRODUCTION

Mild cognitive impairment (MCI) is characterized as the intermediate stage between cognitive changes associated with normal aging and dementia[1]. Depending on the cohort examined, between 10 to 17.6% of older adults with MCI progress to Alzheimer’s Disease (AD) annually, but some may stabilize or even cognitively improve[2]. Thus, improving our biomarkers to detect MCI or predict the progression from MCI to dementia is critical. Mirroring the shift in understanding of AD as not only driven by neurodegeneration, but also by brain vascular damage, MCI is increasingly recognized as having a vascular component[3]. As a clinical syndrome, MCI is classified into two main subtypes, amnestic and non-amnestic, based on the presence or absence of memory impairment. Non-amnestic MCI has been more commonly associated with cerebrovascular pathology, whereas amnestic MCI has been predominantly linked to proteinopathies[4]. However, accumulating evidence indicates that cerebrovascular changes can exacerbate proteinopathies and accelerate neurodegeneration, underscoring the importance of vascular pathology across both MCI subtypes[5,6].

In this growing body of research on vascular contributions to cognitive impairment, the protein galectin-3 (GAL3) has been rising in prominence. GAL3 is a multifunctional β-galactoside-binding lectin involved in a range of physiological and pathological responses. GAL3’s role in the development and progression of cardiovascular diseases is well-established[7], and its contributions to neurodegeneration have recently attracted considerable attention[8]. GAL3 has been found to be upregulated in disease-associated microglia, colocalizing with amyloid plaques in AD[9–12]. While the functional role of GAL3 in DAM is yet to be fully elucidated, GAL3 can mediate the TLR4-associated inflammatory pathway, promote phagocytosis, and induce sterile inflammation[8]. Additionally, GAL3 is expressed by other cell types in the brain such as reactive astrocytes[13]. Thus, GAL3 expression is a target of great interest for better understanding AD progression and as a potential biomarker for MCI[8]. Despite these promising associations, the use of GAL3 as a biomarker for neurodegenerative diseases faces several limitations. GAL3 is involved in various physiological and pathological processes across different tissues, leading to its elevated levels in a range of conditions beyond neurodegenerative diseases, such as cardiovascular and renal disorders[14]. Thus, for serum GAL3 levels to be interpreted as a biomarker for MCI and AD in clinical settings, a method to assess GAL3 specifically from the brain is necessary. Plasma proteomics lack the specificity to discriminate cortical from serum concentrations, while positron emission tomography (PET) imaging can assess glial activation in the brain but is time-consuming, expensive, and limited in availability[15–17].

Extracellular vesicles (EVs) could serve as a window for measuring brain-specific GAL3. EVs are nanoscale, lipid membrane-bound particles released by cells bearing membrane proteins and cargo reflective of their cell of origin and its physiological state, allowing for specific targeting of EVs from brain glial cells[18]. Importantly, EVs can cross the blood-brain barrier (BBB) via transcytosis or CSF flow through the arachnoid granulations, making them readily detectable in peripheral blood circulation and thus an easily accessible biomarker[18,19]. We previously demonstrated that circulating brain-specific EVs are associated with stroke and AD[20–22], while other groups have explored GAL3 in plasma-derived EVs as a biomarker for glioma[23]. Therefore, brain-derived EVs in blood circulation could serve as an accessible method of assessing brain glia-specific GAL3 as a potential biomarker for MCI.

In this study, we investigated the ability of glia cell-specific EVs containing GAL3 to distinguish older adults with MCI from cognitively unimpaired (CU) controls, using a rapid assay based on nanoscale flow cytometry (nFC) [20] to quantify microglia- and astrocyte-specific EVs containing GAL3 while also integrating light scatter as a novel biomarker metric. We report successful discrimination of MCI plasma samples using a using a combination of glial cell-specific GAL3^+^ EV concentration and light scatter metrics, achieving receiver operating characteristic curve-area under the curve (ROC-AUC) values >0.85, with model performance further assessed by corrected Akaike information criterion and Brier score.

## 2 METHODS

### 2.1 Participant selection

Participants were part of the Gait and Brain Study[24] (NCT03020381), an ongoing prospective cohort study designed to determine whether quantitative gait deficits can predict incident cognitive and mobility decline and progression to dementia among community dwelling older adults. Design and logistics have been described in detail elsewhere[25,26]. All participants underwent a comprehensive baseline evaluation as well as semi-annual assessments during 10 years of follow-up. Participants were diagnosed with MCI if they scored 0.5 on the Clinical Dementia Rating scale and satisfied the following 4 criteria: (1) subjective cognitive challenges; (2) objective cognitive impairment in at least 1 of the following cognitive domains: memory, executive function, attention, and language; (3) preserved activities of daily living confirmed by a clinician’s interviews; and (4) absence of dementia using criteria from the Diagnostic and Statistical Manual of Mental Disorders (Fourth Edition, Text Revision). For this study, a nested cohort of participants was selected from the Gait and Brain Study cohort who were (1) diagnosed with MCI (n=24) or unimpaired cognition (n=31) through normal clinic operations based on published diagnostic criteria for MCI[27,28] and (2) had blood samples available to be studied. Exclusion criteria were (1) clinical, imaging, or laboratory evidence of another disease-causing neurological symptoms (e.g., significant head injury or stroke, substance abuse) or (2) unstable psychiatric disease.

### 2.2 Plasma collection

At baseline assessment, blood was collected from each participant after venipuncture into ethylenediaminetetraacetic acid–coated collection tubes. Plasma is isolated via two rounds of centrifugation (2500 g for 15 minutes at 4°C) and then stored at −80°C.

### 2.3 Nanoscale flow cytometry

Isolated plasma was thawed once at room temperature and separated into 50 μL aliquots before refreezing at −80 °C; samples were all run on their second thaw cycle. Plasma aliquots were thawed at room temperature prior to incubating 10 µL of plasma with combinations of the following antibodies at room temperature for 30 min: anti-TMEM119 Coralite-647 (200 ng/sample, Proteintech CL647-66948), anti-GFAP Alexa Fluor-647 (200 ng/sample, Santa Cruz Biotech sc-33673), and anti-GAL3 CoraLite-488 (200 ng/sample, Proteintech CL488-14979), without any wash steps after incubation. Operators were blinded to participant diagnoses, and all samples from the same participant were run on the same day to minimize variability. All incubations had a final concentration of 0.0125% Triton-X-100 to permeabilize EVs and minimize lysis[29]. After incubation, samples were diluted 75-fold (for a final dilution of 150-fold) and triplicates of each incubation were run on the Apogee A50 Microplus Nanoflow Cytometer (Apogee Flow Systems Inc). Instrument settings to achieve data linearity using the Apogee nanoflow cytometer have been previously published and followed in this study[30].

Prior to running plasma samples, it was ensured that background levels of buffer (PBS) did not exceed 200 events/s and standardized beads were run to confirm they were measured at their stock concentration of 5000 events/s. The following instrument settings were kept consistent across all samples: sheath pressure: 150 mbar, flow rate: 150 µL/min for 120 µL, lasers: 50 mW 638 nm (red), 50 mW 488 (green), 50 mW 405 nm (blue). Light scatter of events was produced using the 405 nm laser, with thresholds to eliminate background noise of 3 a.u. for short-angle light scatter (SALS) and 20 a.u. for long-angle light scatter (LALS). Photomultiplier tube (PMT) voltages: SALS (350 V), LALS (300 V), L638-Red (475 V), L488-Grn (500 V), L405-Blu (450 V). Supplemental Figure S1 displays silicon beads for comparison of EV sizes, fluorescent polystyrene beads, and controls for unlabelled plasma, dilution reagent (phosphate-buffered saline [PBS]), and individual fluorescent antibodies. Outputs of EV numbers are reported as events/μL, which represents the concentration of labeled particles detected after gating by fluorescent channel of antibodies used.

### 2.4 Cognitive assessment

All participants completed at baseline a comprehensive battery of neurocognitive tests that included the Montreal Cognitive Assessment (MoCA), the Mini-Mental State Examination (MMSE), the Trail Making Test Parts A and B (TMT A/B), the Digit Span Tests (Forwards and Backwards), and the Rey Auditory Verbal Learning Test (RAVLT). Baseline cognitive assessment data were used for correlation analyses.

### 2.5 Data analyses

Statistical analyses were implemented using JASP 0.96.0 and the pROC and built-in stats packages in R 4.6.0. For demographic comparisons between individuals with MCI vs CU controls, Welch’s t-tests or Mann-Whitney tests were used as appropriate for continuous variables based on normality assumption checks. For categorical variables, Chi-Square tests of independence or Fisher’s Exact tests were used as appropriate based on expected cell counts. For log-transformed EV metrics, generalized linear models (GLMs) were used for group comparisons, adjusted for age and sex. Gaussian GLMs with identity link functions or gamma GLMs with log link functions were used based on the normality and shape of the variable distributions. Spearman’s partial correlations were used to analyze the associations between log-transformed EV metrics and cognitive test scores, adjusted for age and sex. EV light scatter distribution shapes were adjusted for age and sex and compared between cognitive groups by regressing light scatter distributions on age and sex, extracting the residuals, and then applying two-sample Kolmogoriv-Smirnov tests on those residuals. To account for multiple comparisons, p-values were adjusted using the Benjamini-Hochberg false discovery rate (FDR) procedure. Corrections were applied independently within each family of analyses described earlier. For all families of analyses, a critical FDR threshold of p<0.05 was used to determine statistical significance.

The diagnostic value of biomarker metrics was analyzed using multivariable logistic regression models, with hierarchal inclusion of each predictor. Model performance was evaluated from multiple perspectives using ROC-AUC, likelihood ratio relative to the null model (Δχ_2_), corrected Akaike information criterion (AICc), and Brier score.

## 3 RESULTS

### 3.1 Nested cohort demographics

In the study, we identified a nested cohort of 55 participants (MCI, n=24; CU, n=31) from the Gait and Brain Study[24] who had plasma samples available at baseline. Demographic information and cognitive status are shown in Table 1. CU participants were significantly younger than MCI subjects (p = 0.002) but did not differ in years of education, body-mass index (BMI), or blood pressure. The prevalence of cardiovascular co-morbidities did not significantly differ in MCI (Supplemental Table S1). Participants with MCI demonstrated significantly worse poorer cognitive performance on all cognitive tests (p<0.05) excluding the Forward Digit Span test.

**Table 1.** Demographics and cognitive performance of the selected nested cohort.

|  |  | **CU** | **MCI** | **Test statistic** | **p value** |
|---|---|---|---|---|---|
| **Sex (male/female), n** |  | 8/23 | 12/12 |  |  |
| **Age, years** | Mean (SD) | 67.74 (6.40) | 73.75 (6.88) | -3.310<sup>a</sup> | 0.002* |
|  | Range | 61 – 84 | 60 – 82 |  |  |
| **Education, years** | Mean (SD) | 15.26 (3.232) | 14.44 (3.174) | 0.943<sup>a</sup> | 0.350 |
| **BMI, kg/m<sup>2</sup>** | Median (IQR) | 26.40 (7.300) | 28.30 (5.033) | 276.0<sup>b</sup> | 0.105 |
| **sBP, mmHg** | Mean (SD) | 141.8 (21.67) | 140.1 (18.31) | 0.312<sup>a</sup> | 0.756 |
| **dBP, mmHg** | Mean (SD) | 83.40 (9.021) | 78.88 (9.652) | 1.774<sup>a</sup> | 0.082 |
| **MMSE** | Median (IQR) | 29.00 (2.000) | 26.00 (1.500) | 637.0<sup>b</sup> | <0.001* |
|  | Range | 26 – 30 | 22 – 30 |  |  |
| **MoCA** | Median (IQR) | 28.00 (2.00) | 23.00 (5.250) | 673.5<sup>b</sup> | <0.001* |
|  | Range | 22 – 30 | 13 – 28 |  |  |
| **MoCA–MIS** | Median (IQR) | 14.00 (2.000) | 9.000 (5.500) | 640.0<sup>b</sup> | <0.001* |
| **TMT-A, seconds** | Median (IQR) | 27.46 (9.860) | 35.32 (12.70) | 225.5<sup>b</sup> | 0.013* |
| **TMT-B, seconds** | Median (IQR) | 75.00 (37.25) | 110.7 (63.78) | 165.0<sup>b</sup> | <0.001* |
| **Forward Digit Span** | Mean (SD) | 9.839 (1.864) | 9.250 (1.775) | 1.193<sup>a</sup> | 0.238 |
| **Backwards Digit Span** | Median (IQR) | 6.000 (2.000) | 5.000 (2.000) | 502.5<sup>b</sup> | 0.025* |
| **RAVLT–IR** | Mean (SD) | 9.387 (2.704) | 5.063 (2.972) | 5.565<sup>a</sup> | <0.001* |
| **RAVLT–DR** | Median (IQR) | 8.000 (4.000) | 4.000 (4.250) | 646.5<sup>b</sup> | <0.001* |

Abbreviations: CU = cognitively unimpaired; MCI = mild cognitive impairment; SD = standard deviation; IQR = interquartile range; BMI = body-mass index; sBP = systolic blood pressure; dBP = diastolic blood pressures; MMSE = Mini Mental State Examination; MoCA = Montreal Cognitive Assessment; MIS = memory index score; TMT-A/B = Trail Making Test A/B; RAVLT = Rey Auditory Verbal Learning Test; IR = immediate recall; DR = delayed recall
a: t-statistic from Welch’s t-test.
b: U-statistic from Mann-Whitney U test.
\*: statistically significant as determined by p<0.05

### 3.2 Circulating microglial EVs containing GAL3 are significantly decreased in MCI patients

To quantify the concentration of GAL3^+^ microglial EVs (MEVs) and astrocytic EVs (AEVs) in participant plasma, CU or MCI plasma samples were analyzed using nanoflow cytometry co-labelled for glial-cell specific markers and GAL3 using fluorescent antibodies. Transmembrane protein 119 (TMEM119) was used as a microglia-specific marker, while glial fibrillary acidic protein (GFAP) was used as an astrocyte-specific marker.

Estimated marginal means (EMM), adjusted for age and sex, indicated that participants with MCI had lower circulating log-transformed TMEM119^+^/GAL3^+^ events/µl (EMM = 9.185, 95% CI [9.011, 9.360]) than participants with cognitively unimpaired (EMM = 9.559, 95% CI [9.398, 9.719]), indicating that MCI participants had significantly less circulating GAL3^+^ MEVs (p=0.004, Fig. 1E). Considering the diversity of glial cell phenotypes and variability with absolute EV counts, we also compared the percentage of GAL3^+^ EVs out of total MEVs or AEVs (%GAL3^+^ MEVs and %GAL3^+^ AEVs respectively) as a metric for the relative abundance of GAL3^+^ EVs amongst other phenotypic EVs released by microglia and astrocytes. These metrics were calculated as follows:

%GAL3+ MEVs = __________

%GAL3+ AEVs = __________

**Figure 1.**
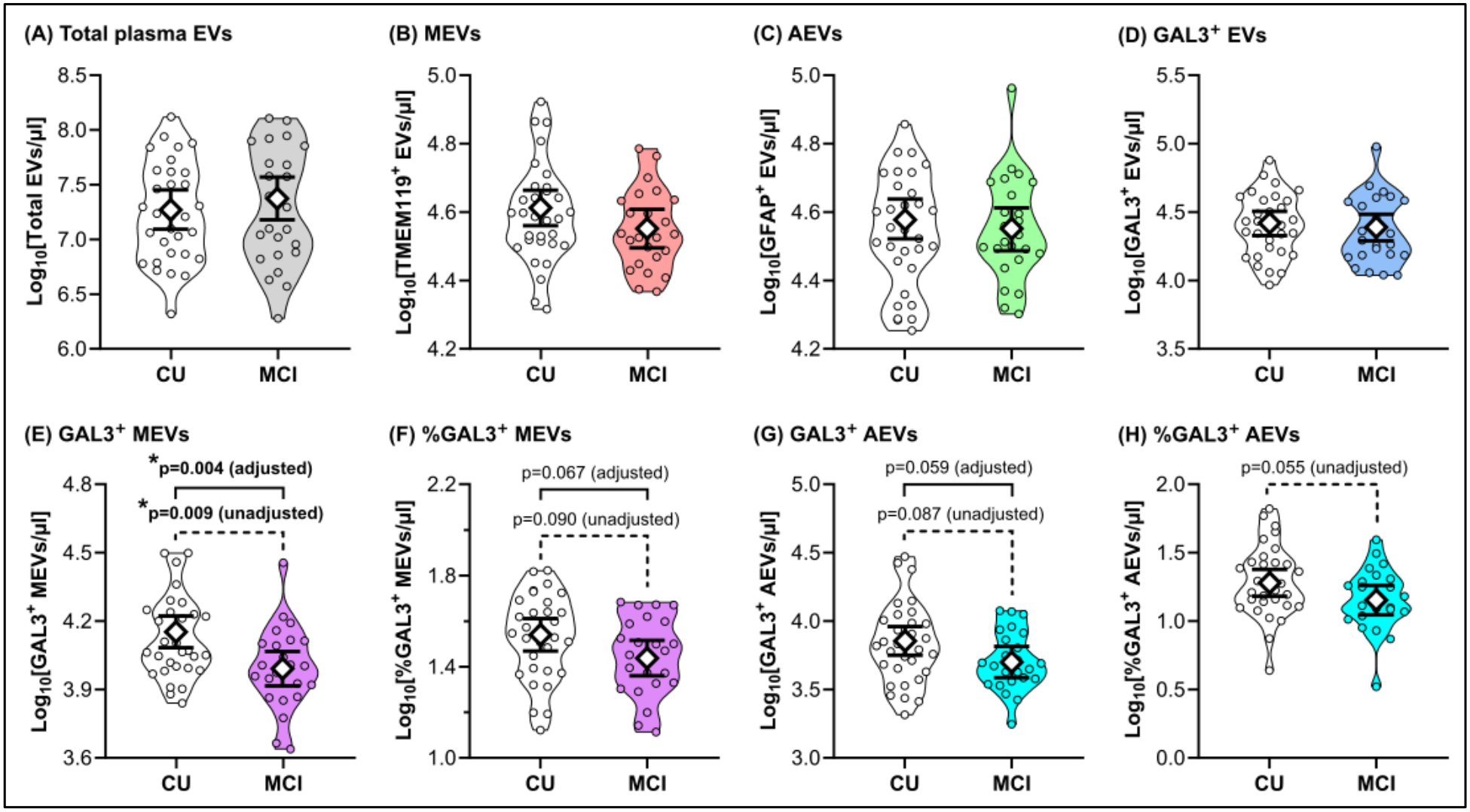
Circulating microglial EVs containing GAL3 are significantly decreased in subjects with MCI. Violin plots show the comparison between participants with cognitively unimpaired (CU) and MCI for unadjusted (A) total EVs, (B) microglial EVs, (C) astrocytic EVs, (D) GAL3+ EVs, (E) microglial EVs containing GAL3, (F) percentage of microglial EVs containing GAL3, (G) astrocytic EVs containing GAL3, and (H) percentage of astrocytic EVs containing GAL3 distributions, with individual observations shown as jittered points. Diamonds () indicate age and sex-adjusted estimated marginal means ± 95% CI from Gaussian generalized linear models with identity link functions. * indicates p<0.05 (likelihood ratio test), labelled as before or after covariate adjustments. EVs = extracellular vesicles; CU = cognitively unimpaired; MCI = mild cognitive impairment; MEVs = microglial EVs; AEVs = astrocytic EVs; GAL3 = galectin-3.

There were no significant differences between CU and MCI for %GAL3^+^ MEVs or AEVs, although both were numerically lower in MCI (Fig. 1F,H). No significant differences were seen between cognitive conditions in total EVs or any single-labelled EVs (Fig. 1A-D, Supplemental Table S2).

### 3.3 Light scatter differences in EVs between cognitive statuses

Since the concentration of GAL3^+^ MEVs was significantly decreased in participants with MCI, we next explored if other EV characteristics differed in the same dataset. EV SALS and LALS (equivalent to forward and side scatter respectively in standard flow cytometry) could serve as a proxy for particle size and complexity[31]. First, the medians of the SALS and LALS distributions of labelled EVs were compared. Estimated marginal means (EMM), adjusted for age and sex, indicated that GAL3^+^ MEVs in MCI participants had significantly greater median SALS (p=0.012, EMM = 3.328, 95% CI [3.213, 3.443]) than CU participants (EMM = 3.118, 95% CI [3.012, 3.223]). Compared to silicon sizing reference beads (Fig. 2A), this corresponds to a reduction in the number of 180 nm-diameter EVs and a shift towards larger EV sizes, particularly around the 300 nm range based on the distribution curves (Fig. 2B, Supplemental Fig. 2D). However, it must be recognized that the optical properties of silicon beads differ from EVs and may not directly translate in terms of diameter. Median

**Figure 2.**
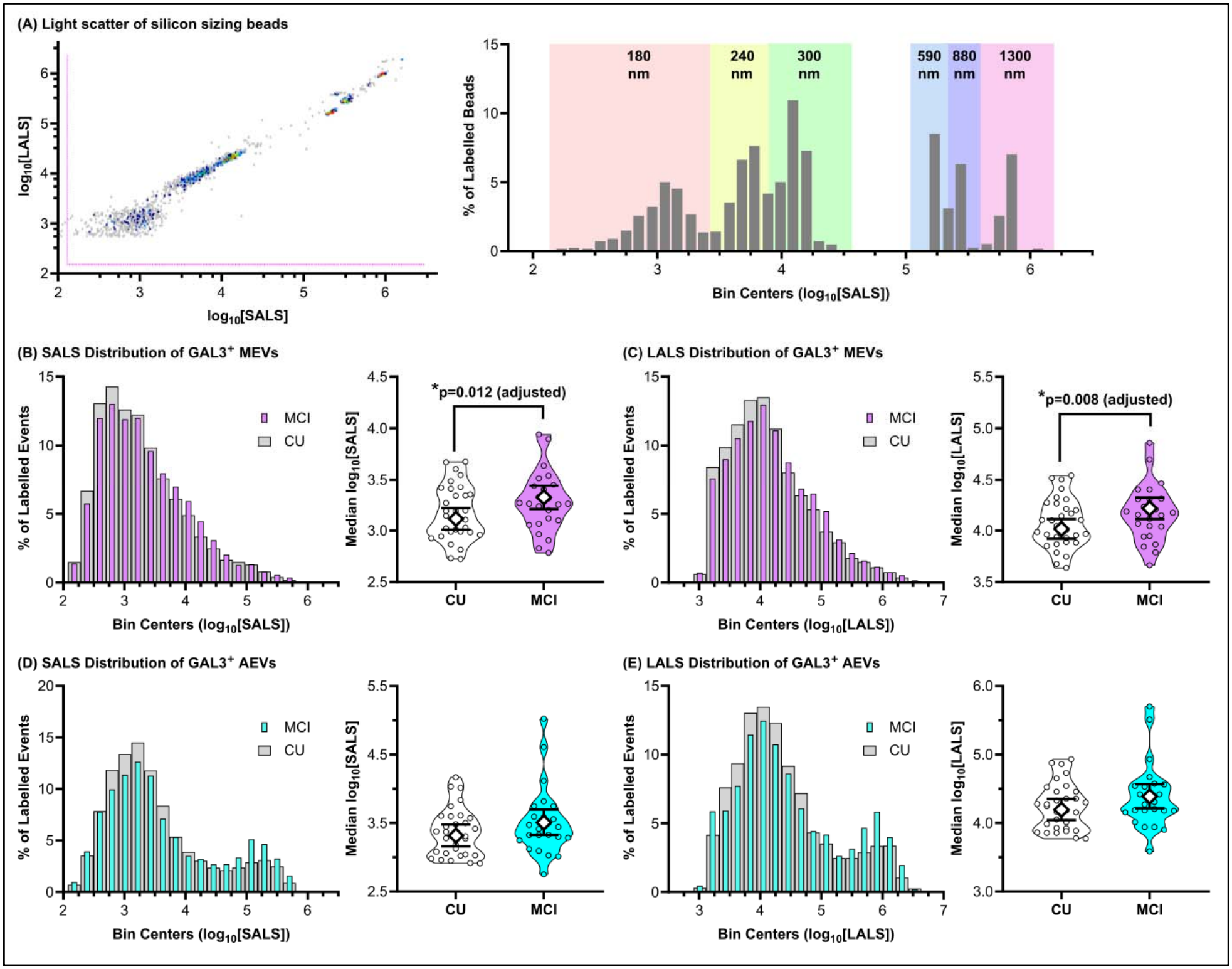
GAL3^+^ microglial EV median light scatter differs significantly between participants with CU or MCI. (A) shows a scatter plot and histogram for silicon sizing beads as a reference for the relation of SALS to particle size. Stacked histograms show the shape of the light scatter distributions averaged by cognitive group and violin plots with jittered points compare the distribution medians for (B) GAL3^+^ microglial EV SALS, (C) GAL3^+^ microglial EV LALS, (D) GAL3^+^ astrocytic EV SALS, and (E) GAL3^+^ astrocytic EV LALS. Diamonds () on the violin plots indicate age and sex-adjusted estimated marginal means ± 95% CI from gamma generalized linear models with log link functions. * indicates p<0.05 (likelihood ratio test), labelled as before or after covariate adjustments. SALS = short-angle light scatter; LALS = long-angle light scatter; CU = cognitively unimpaired; MCI = mild cognitive impairment; MEVs = microglial extracellular vesicles; AEVs = astrocytic extracellular vesicles; GAL3 = galectin-3.

LALS was also significantly greater (p=0.008) for GAL3^+^ MEVs in MCI participants (EMM = 4.218, 95% CI [4.113, 4.322]) compared to CU participants (EMM = 4.017, 95% CI [3.921, 4.113]). Taken together, this suggests that GAL3^+^ MEVs may differ in size and complexity in MCI (Figure 2A-C). Other labelled EVs did not significantly differ in terms of their median light scatter properties (Supplemental Table S3).

However, the median is not a perfect metric for comparing distributions, particularly since we observed that the distribution of AEVs resembled a bimodal distribution (Fig. 2D,E); the median only describes any shift in the central location of a distribution. Thus, we also adjusted the light scatter distributions for age and sex, derived the empirical cumulative distribution function (ECDF) of each distribution, and compared them between cognitive groups to assess differences in the shape of the distributions. The ECDFs of both SALS and LALS distributions were found to not significantly differ between CU and MCI participants for all labelled EV marker combinations (Supplemental Fig. S2, Supplemental Table S4).

### 3.4 Circulating glial EVs containing GAL3 are positively correlated with cognitive abilities

After observing differences in both concentration and light scatter of GAL3^+^ MEVs in MCI, we examined whether these circulating EVs correlate with cognitive test performance score. To do this, collected EV metrics were correlated with cognitive test scores from each participant, and adjusted for age and sex (Fig. 3).

**Figure 3.**
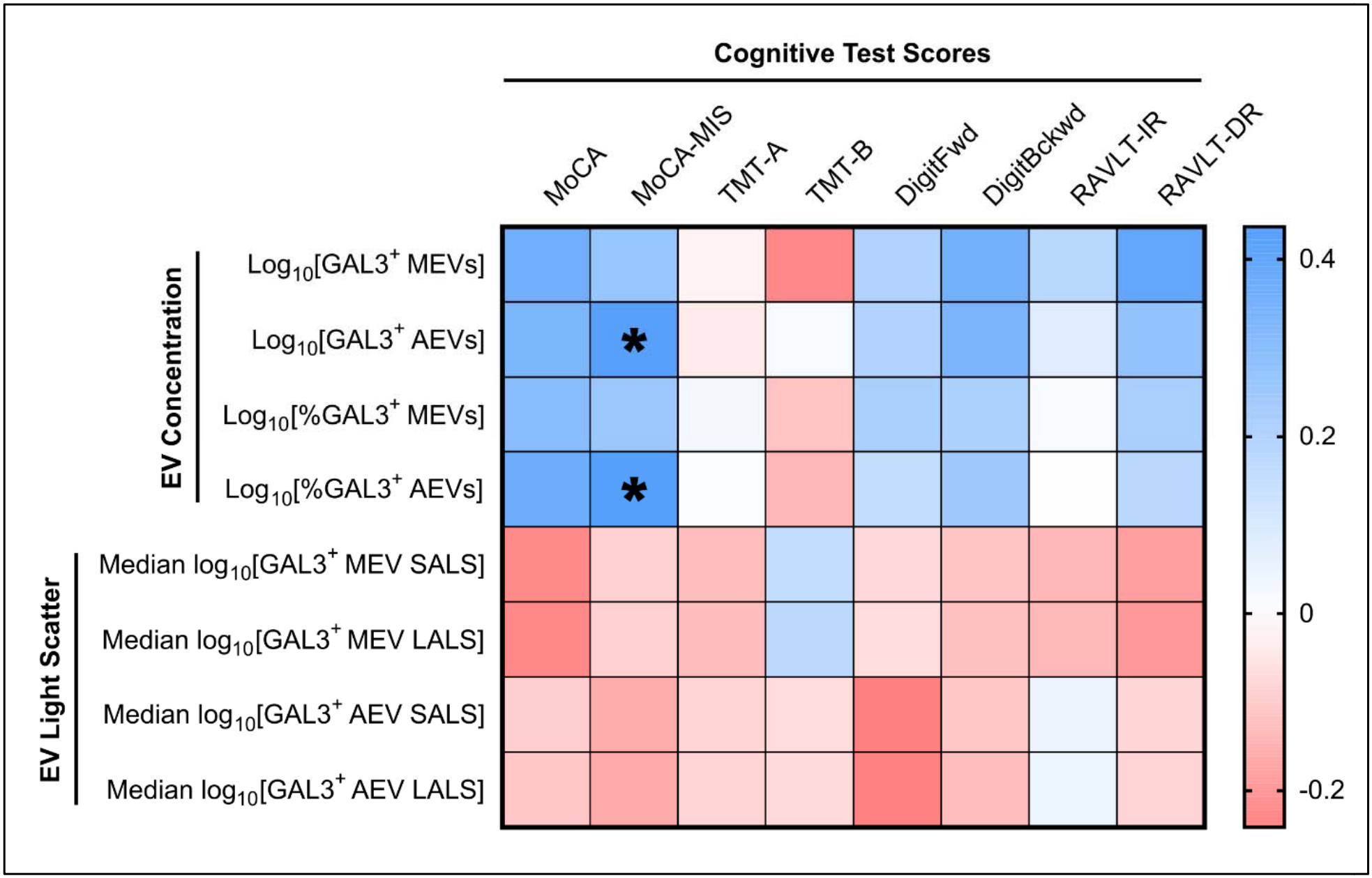
Circulating GAL3^+^ AEVs are significantly positively correlated with episodic verbal memory. The correlogram shows the Spearman’s partial correlation coefficients between cognitive test scores and EV metrics, adjusted for age and sex. **\*** indicates that p<0.05 for the corresponding correlation. EV = extracellular vesicle; MoCA = Montreal Cognitive Assessment; MIS = memory index score; TMT-A/B = Trail Making Test A/B; DigitFwd/Bckwd = Forwards/Backwards Digit Span Test; RAVLT = Rey Auditory Verbal Learning Test; IR = immediate recall; DR = delayed recall; GAL3 = galectin-3; MEVs = microglial EVs; AEVs = astrocytic EVs; SALS = short-angle light scatter; LALS = long-angle light scatter.

MoCA-Memory Index Scores (MoCA-MIS) scores were positively correlated with log-transformed GAL3^+^ and %GAL3^+^ AEVs (Spearman’s rho=0.428 / 0.436; p=0.032 / 0.032 respectively), suggesting that the concentration and relative population of GAL3^+^ AEVs were associated with episodic verbal memory. Interestingly, neither of these AEV metrics were significantly correlated with RAVLT-IR or RAVLT-DR scores. Log-transformed GAL3^+^ and %GAL3^+^ MEVs were not significantly correlated with any cognitive measures. Log-transformed EV light scatter medians were also correlated with cognitive scores to investigate potential relationships with EV size or complexity, but no significant correlations were observed.

### 3.5 Potential of glial-cell specific EVs as discriminative markers

With GAL3^+^ MEVs established to differ in both concentration and light scatter medians in participants with MCI and correlate to cognitive measures, we next tested whether cell-specific GAL3^+^ EVs discriminate individuals with MCI from CU controls.

Multivariable logistic regression (LR) models were trained using combinations of cell-specific EV metrics, with all models adjusted for age and sex.

Hierarchical analyses were conducted to examine whether adding EV predictors improved LR model performance over demographic characteristics alone (Fig. 4A, Supplemental Table S5). In Step 1, the inclusion of GAL3^+^ MEV concentration significantly improved model fit over the age and sex-only model (Δχ² = 7.68, p = 0.006), resulting in an increase in ROC-AUC and decreases in AICc and Brier score (Supplemental Table S5). In Step 2, the addition of GAL3^+^ AEVs offered a small improvement but non-significant improvement discrimination (Δχ² = 1.17, p = 0.280) as measured by an increase in ROC-AUC, changes in AICc <2, and decrease in Brier score[32] (Supplemental Table S5). In Step 3, the addition of SALS medians for both GAL3^+^ MEVs and AEVs again improved ROC-AUC, AICc, and Brier score metrics (Supplemental Table S5), but the improvement in fit was not statistically significant (Δχ² = 4.87, p = 0.088).

**Figure 4.**
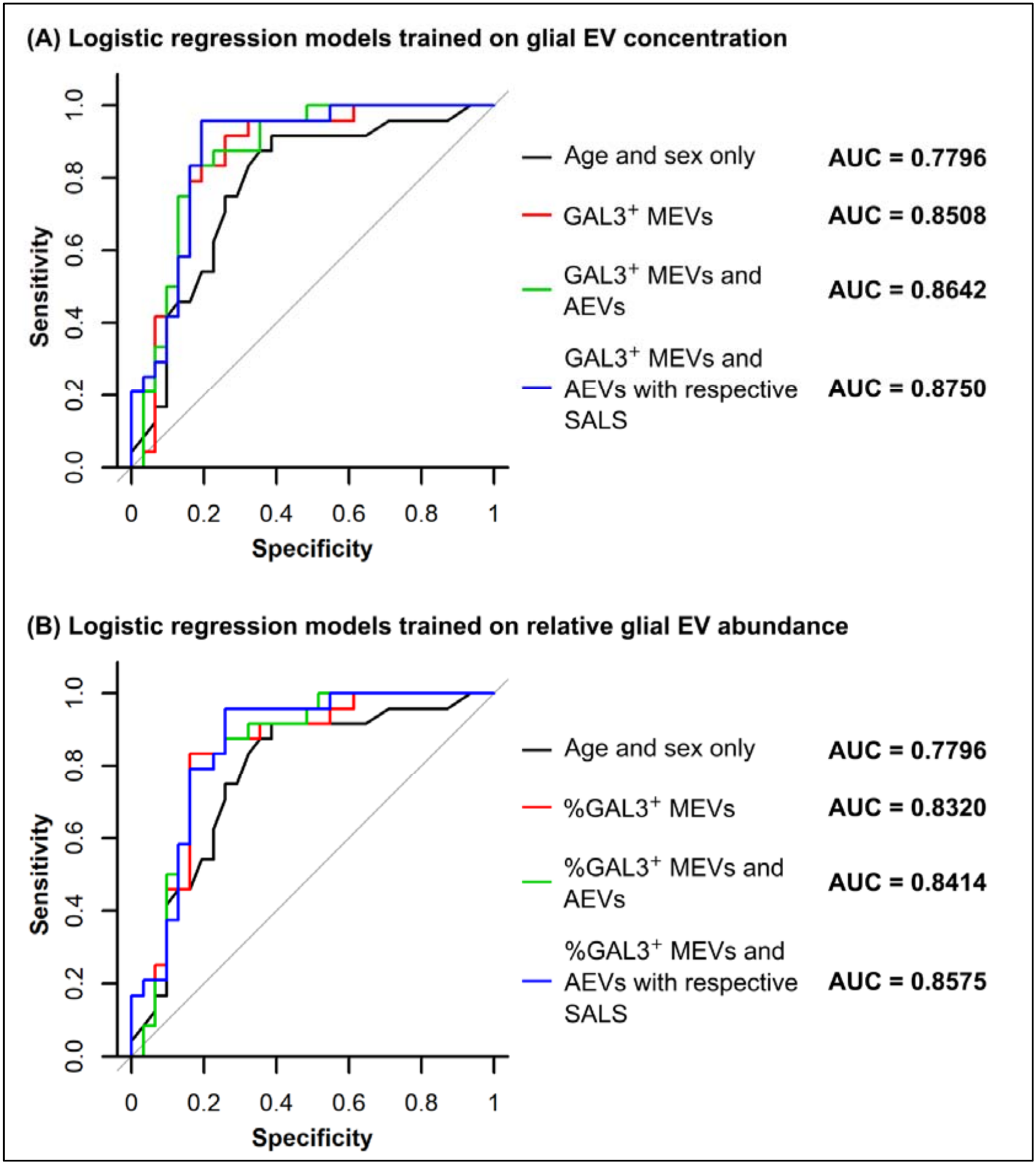
ROC curves of logistic regression models for discrimination of MCI using cell-specific GAL3^+^ EV and light scatter metrics. ROC curves compare the AUCs of the logistic regression models trained on metrics from (A) GAL3^+^ glial EV concentration and (B) relative abundance of the GAL3^+^ glial phenotype, with exact AUC values shown with the legend on the right side. EVs = extracellular vesicles; ROC-AUC = receiver operating characteristic-area under the curve; MEV = microglial EVs; AEV = astrocytic EVs; GAL3 galectin-3; SALS = short-angle light scatter.

These hierarchical analyses were repeated with the relative abundance of EV phenotypes as an alternative metric (Fig. 4B, Supplemental Table S5). Similarly, adding %GAL3^+^ MEVs significantly improved model fit over the age and sex-only model while the further addition of %GAL3^+^ AEVs and their respectively SALS medians did not significantly improve fit relative to previous steps (Δχ² = 4.702 / 1.023 / 5.215, p = 0.033 / 0.312 / 0.074). However, these sequential models still showed improvement in ROC-AUC and Brier scores, as well as a shift in AICc <2 (Supplemental Table S5). GAL3+ MEV SALS alone is also an effective discriminative biomarker, significantly improving on age and sex-only LR (Δχ² = 6.86, p = 0.009). Overall, this shows that GAL3^+^ glial EV metrics can discriminate MCI from CU, but the additional of multiple cell types or light scatter metrics does not conclusively contribute additional discriminative value.

## 4 DISCUSSION (1500 words limit)

In this cross-sectional study, we report several novel findings regarding the utility of GAL3^+^ glial cell-derived EVs as plasma biomarkers for MCI detection. We show that GAL3^+^ glial cell-specific EVs in human plasma can discriminate cognitive status, with both GAL3^+^ MEVs and AEVs accurately distinguishing MCI from cognitively unimpaired controls. We also demonstrate that EV light scatter, quantified by nFC, is a promising candidate biomarker metric. Combinations of GAL3^+^ glial EV count and light scatter-derived metrics successfully discriminated MCI in multivariable LR analyses. The most promising combination of GAL3^+^ MEV and AEV concentrations and their corresponding light scatter medians distinguished MCI samples with an ROC-AUC of 0.875, compared to 0.780 for age and sex alone.

GAL3 has low baseline expression in the central nervous system (CNS) but is markedly upregulated in reactive glia during neurodegeneration and increased in serum in AD[33,34]. We thus hypothesized that GAL3^+^ MEVs and AEVs would increase in MCI. We instead observed that GAL3^+^ MEV concentration decreased in MCI after age and sex adjustments. This seemingly counterintuitive finding could be explained by either the cross-sectional timepoint or GAL3’s interactions with EV release pathways. A growing consensus in the field suggests that initial microglial responses in disease are protective but become dysfunctional over time from sustained activity[35,36]; our results may reflect an early shift in GAL3^+^ expression, where GAL3+ MEVs initially decrease but increase later as disease progresses and microglia shift towards pathological phenotypes. Alternatively, research has shown that intracellular accumulation of pathological proteins (e.g., α-synuclein, tau) can damage endocytic membranes, leading to colocalization with GAL3 and their subsequent release in EVs[37]. A decrease in GAL3^+^ MEVs in MCI could indicate that microglia are effectively degrading pathological proteins early in disease progression, or that they are releasing GAL3 extracellularly rather than packaging it into EVs. While we observed this decrease in GAL3^+^ MEV concentration, %GAL3^+^ MEVs (proportion of GAL3^+^ EVs out of total MEVs) did not significantly change in MCI. This may reflect limited statistical power but could also indicate that broad microglial behaviour shifts in MCI, but not the relative populations of specific microglial phenotypes. We also did not see significant changes in GAL3^+^ AEVs. While astrocytes undergo transcriptional remodeling and phenotypic shifts similar to microglia in neurodegeneration, early disease-related microglial phenotypes may suppress changes in astrocyte phenotypes until later in disease progression[38].

We observed that GAL3^+^ AEVs positively correlated with MoCA-MIS scores; this score reflects free verbal recall and cued recall and recognition[39,40]. Though GAL3^+^ AEVs did not significantly change in MCI, astrocytes are critical for the maintenance of synaptic connectively and hippocampal plasticity[41,42]; reactive astrogliosis may disrupt these functions even before overt GAL3^+^ AEV changes become detectable at the group level. In contrast, GAL3^+^ MEVs are significantly decreased in MCI but don’t correlate with cognitive test scores, potentially reflecting upstream pathology present in MCI but not yet translating into measurable cognitive differences[43].

The positive association between GAL3^+^ AEVs and verbal episodic memory contrasts with previous research showing that GAL3 in serum and CSF negatively correlated with cognition[33,44], but we notably focused on circulating GAL3^+^ AEVs rather than free-floating GAL3 in biological fluids. GAL3 is released by a range of epithelial and myeloid cells aside from astrocytes, so our findings suggest an astrocyte-specific association[33]. Interestingly, GAL3^+^ AEVs did not correlate with the RAVLT-IR or RAVLT-DR. Though the MoCA-MIS and RAVLT-IR/DR all measure verbal episodic memory, the MoCA-MIS includes cued verbal recall while the RAVLT derivatives more specifically evaluate other aspects: encoding and learning efficiency (RAVLT-IR) and retention and retrieval (RAVLT-DR)[45]. These aspects are associated with different neural pathways in the brain and our observations may reflect astrocyte specificity to these pathways[46].

EV detection using nFC can provide richer metrics than just labelled EV counts, but this direction is relatively unexplored for biomarkers. In this study, in additional to glial EV concentration and relative abundance of GAL3^+^ phenotypes, EV light scatter was quantified in patient plasma samples. nFC quantification and analyses revealed that GAL3^+^ MEV median SALS and LALS are significantly increased in MCI. While not as robustly validated as in classical flow cytometry, nFC light scatter reflects a combination of EV diameter, refractive index, and molecular density and can serve as a proxy for EV size and internal complexity[31,47]. The observed upward shifts in SALS and LALS suggest that GAL3^+^ MEVs increase in size and complexity in MCI, consistent with studies showing that plasma EV size increases during AD progression[48]. This potentially reflects altered EV biogenesis pathways in disease; EV release pathways shifting from smaller exosomes to larger microvesicles, or altered ESCRT complex activity increasing EV size and how much material is packed into each particle[49]. Because EV subtype and size is linked to cargo composition, light scatter changes may reflect biologically meaningful changes in the intercellular signalling of activated glia, warranting future multi-omic cargo characterisation. Additional analyses comparing the SALS and LALS distribution shapes instead of the medians revealed no significant differences for both MEVs and AEVs, suggesting that in MCI, EV light scatter primarily changes in the central location of the distribution rather than the overall shape.

The biological implications of GAL3^+^ glial EVs ultimately translated to diagnostic utility, where they were effective biomarkers in LR models for distinguishing individuals with MCI from CU controls. LR models using GAL3^+^ MEV and AEV concentrations, relative abundance, or light scatter metrics individually could distinguish MCI from NC with ROC-AUC ranging from 0.8038 to 0.8508 (all models included age and sex as co-predictors). Combining these biomarkers further improved LR performance. Including SALS medians with GAL3^+^ MEV and AEV concentrations increased the ROC-AUC to 0.8750, demonstrating the novel utility of EV light scatter measured by nFC as a biomarker. Notably, this improvement did not come at the expense of other performance metrics; AICc changed <2 and Brier score decreased, demonstrating no change in information loss and better probabilistic accuracy respectively. The ROC-AUC values of ≥0.80 achieved by multivariable LR models incorporating GAL3^+^ glial EV metrics fall within the range reported for p-tau181/217 and Aβ42/40, currently the most rigorously validated plasma AD biomarkers, which achieved ROC-AUC values of 0.80 to 0.989 in large multisite cohorts[20,50]. However, those estimates derive from large cohorts, often against amyloid status, whereas ours are apparent estimates from a small sample against clinical diagnosis. Importantly, GAL3^+^ MEVs and AEVs index the neuroinflammatory axis and cell behaviour rather than amyloid or tau pathology, suggesting potential complementarity with established ATN biomarkers and supporting further exploration into multi-analyte panel studies.

Several limitations of this study warrant consideration. The nested cohort of 55 participants constrained the statistical power and generalizability of diagnostic performance estimates. Accordingly, our study was underpowered for analysing potential sex-specific effects, a meaningful gap given that biological sex influences glial reactivity and AD epidemiology[51,52]. GAL3^+^ MEVs and AEVs were only explored as biomarkers cross-sectionally and not directly compared to other biomarkers such as plasma amyloid and tau. Although all models were adjusted for age and sex, residual confounding cannot be excluded, and age and sex alone achieved an ROC-AUC of 0.780. Cardiovascular co-morbidities did not demonstrate statistically significant independent contributions and were not retained to keep the final LR models parsimonious. MCI subtype, renal co-morbidities, and APOE status were not available for this nested cohort. Additionally, though the GAL3^+^ and %GAL3^+^ MEV LR models improved in terms of ROC-AUC, AICc, and Brier score with the sequential additional of AEV and SALS EV metrics, their likelihood ratios determined by Chi-square did not significantly improve; AEV and SALS metrics did not conclusively contribute additional discriminative value for a cohort of the size used in this study, but p-values < 0.10 for the inclusion of EV SALS medians are encouraging for further investigation. Validating these results in a larger cohort with additional clinical data, potentially expanding to explore prognostic value with longitudinal data, is the natural next step in validating the utility of this promising and accurate EV-based diagnostic.

Previous studies have found associations between EVs and MCI; however, to our knowledge, this study is the first to examine GAL3^+^ glial cell-specific EVs in a clinical MCI population and the first to leverage the breadth of metrics available from nFC, looking at not only EV counts but also relative abundance of glial cell phenotypes and vesicle light scatter as biomarker metrics. While previous approaches have employed nanoparticle tracking analysis (NTA) to quantify fluorescently labelled EVs and vesicle size, nFC is much higher throughput and can reliably work with sample volumes as low as 10 µL, making nFC much more attractive as a potential biomarker platform[20,21]. We show that GAL3^+^ glia cell-specific EVs can discriminate MCI, demonstrating a proof-of-concept dual labelling paradigm – cell-of-origin combined with activation-state phenotyping – that could potentially be applied across neurological diseases driven by specific glial subpopulations. nFC-based assays for cell-specific phenotypic EVs, looking at EV counts and light scatter, open a new direction for more information-rich biomarkers and improved early detection of MCI and AD progression to improve patient care.

## CONSENT STATEMENT

Ethics approval was obtained from the Western University Health Sciences Research ethics board and written informed consent was obtained from participants at enrollment. All human subjects provided broad, informed consent for future research use of biospecimens.

## Data Availability

All data produced in the present study are available upon reasonable request to the authors

## ACKNOWLEDGMENTS

Dr. Montero-Odasso’s programme in Gait and Brain Health is supported by grants from the CIHR (MOP211220, PJT153100), the Canadian Consortium on Neurodegeneration in Aging (CCNA; FRNCNA137794), the Weston Family Foundation (Brain Health Grant BH210118) and the Innovation Fund of the Alternative Funding Plan of the Academic Health Sciences Centres of Ontario. He holds the Wolfe Distinguished Professorship in Aging from Western University, Canada.

