## Supplemental material for "Galectin-3-positive glial cell-specific extracellular vesicles distinguish mild cognitive impairment"

Supplemental Tables and Figures: 7

**Corresponding Author:**

Shawn Whitehead, PhD

Department of Anatomy and Cell Biology

454 Medical Sciences Building

Western University

London, Ontario

N6A 3K7

519 661-2111 x80440

[shawn.whitehead@uwo.ca](mailto:shawn.whitehead@uwo.ca)

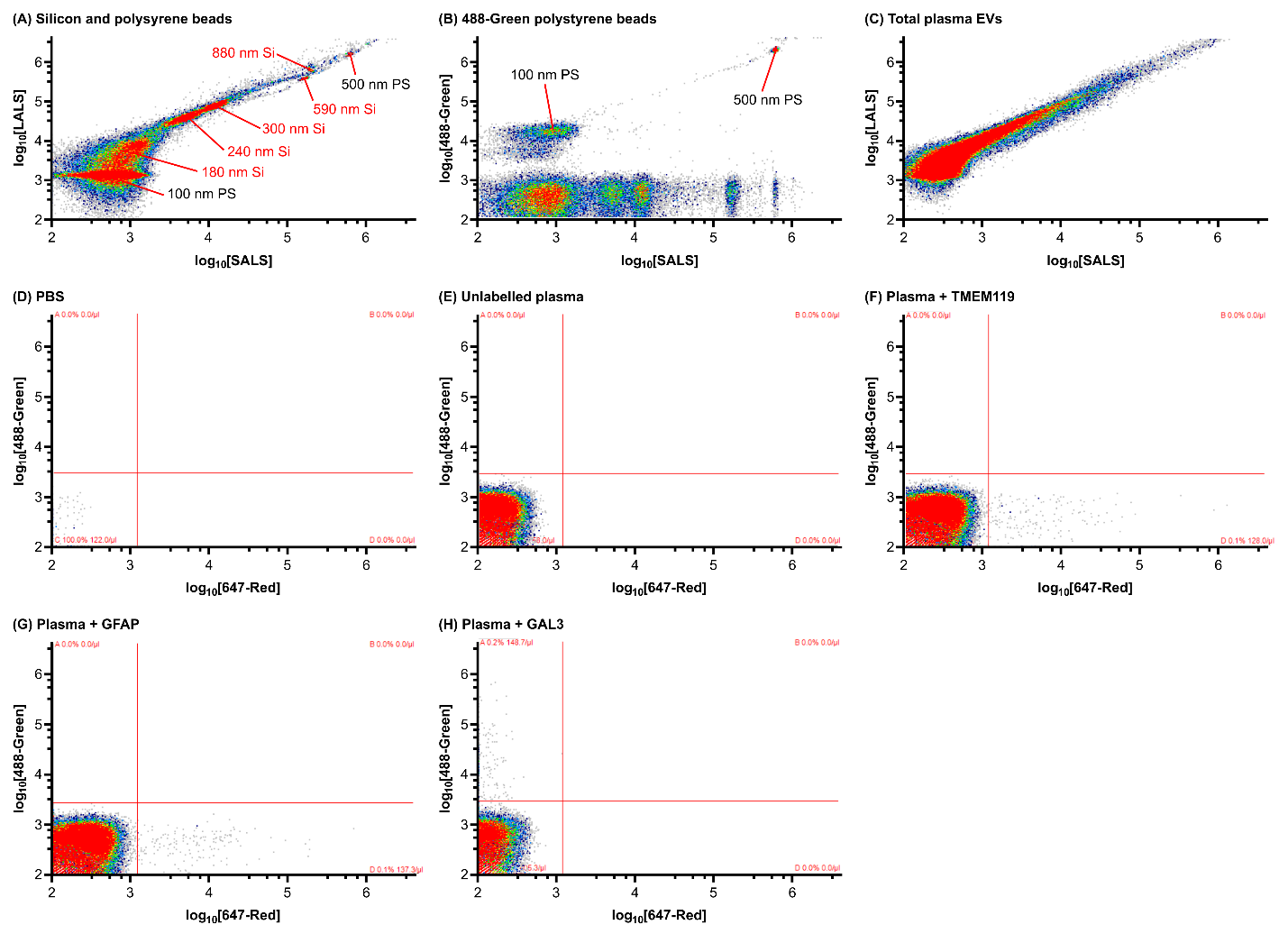

**Figure S1. Nanoflow detection of TMEM119, GFAP, GAL3, and standardized beads in human plasma.** (A-B) Scatter plots of silicon beads (180, 240, 300, 590, and 880 nm) and 488-conjugated polystyrene beads (100 and 500 nm). (C) Scatter plot of total plasma EVs. (D-H) Scatter plots of PBS, unlabelled plasma, and plasma labelled with either TMEM119-647, GFAP-647, or GAL3-488 in 647-Red, 488-green, and dual-labelled channels with quadrant statistics. SALS, short-angle light scatter;

LALS, long-angle light scatter; PS = polystyrene; EVs = extracellular vesicles; TMEM119 = transmembrane protein 119; GFAP = glial fibrillary acidic protein; GAL3 = galectin-3;

| **Table S1.** Cardiovascular co-morbidities of selected nested cohort. | | | | | |
| --- | --- | --- | --- | --- | --- |
|  | | **CU** | **MCI** | **Test statistic** | **p value** |
| **Hypertension** | n (%) | 11 (35.48%) | 14 (58.33%) | 2.849 ^a^ | 0.091 |
| **Myocardial infarction** | n (%) | 2 (0.0645%) | 3 (0.1250%) | 2.044 ^b^ | 0.375 |
| **Congestive heart failure** | n (%) | 1 (0.0323%) | 0 (0%) | 0.000 ^b^ | 0.756 |
| **Coronary artery bypass** | n (%) | 0 (0%) | 3 (0.1250%) | Infinity ^b^ | 0.077 |
| **Angiopathy** | n (%) | 2 (0.0645%) | 1 (0.0417%) | 0.6355 ^b^ | 1.000 |
| **Atrial fibrillation** | n (%) | 1 (0.0323%) | 1 (0.0417%) | 1.298 ^b^ | 1.000 |
| **Angina** | n (%) | 1 (0.0323%) | 1 (0.0417%) | 1.298 ^b^ | 1.000 |
| **Stroke,**  **Transient ischemic attack, Arrythmia** | n (%) | 0 (0%) | 0 (0%) | N/A | N/A |
| Abbreviations: CU = cognitively unimpaired; MCI = mild cognitive impairment  a: χ² from Chi-square test of independence  b: Odds ratio from Fisher’s exact test | | | | | |

| **Table S2.** Estimated marginal means of log-transformed EVs between cognitive groups for Gaussian generalized linear models with identity link functions, with and without sex/age adjustments | | | | | | |
| --- | --- | --- | --- | --- | --- | --- |
| **EV type**  **(log-transformed)** | | **CU** |  | **MCI** |  | **p value** |
|  |  | EMM | 95% CI | EMM | 95% CI |  |
| **Total EV** | Non-adjusted | 16.69 | 16.29, 17.09 | 16.79 | 16.33, 17.25 | 0.749 |
|  | Adjusted | 16.73 | 16.32, 17.15 | 16.97 | 16.52, 17.42 | 0.462 |
| **MEV** | Non-adjusted | 10.58 | 10.47, 10.69 | 10.47 | 10.35, 10.60 | 0.189 |
|  | Adjusted | 10.62 | 10.50, 10.74 | 10.48 | 10.35, 10.61 | 0.138 |
| **AEV** | Non-adjusted | 10.46 | 10.33, 10.59 | 10.48 | 10.33, 10.63 | 0.856 |
|  | Adjusted | 10.54 | 10.41, 10.68 | 10.48 | 10.33, 10.62 | 0.507 |
| **GAL3^+^ EV** | Non-adjusted | 10.14 | 9.948, 10.34 | 10.05 | 9.832, 10.27 | 0.547 |
|  | Adjusted | 10.18 | 9.967, 10.38 | 10.11 | 9.879, 10.33 | 0.664 |
| **GAL3^+^ MEV** | Non-adjusted | 9.500 | 9.353, 9.647 | 9.197 | 9.030, 9.364 | 0.009* |
|  | Adjusted | 9.559 | 9.398, 9.719 | 9.185 | 9.011, 9.360 | 0.004* |
| **%GAL3^+^ MEV** | Non-adjusted | 3.523 | 3.376, 3.671 | 3.331 | 3.164, 3.499 | 0.090 |
|  | Adjusted | 3.545 | 3.379, 3.710 | 3.308 | 3.128, 3.488 | 0.067 |
| **GAL3^+^ AEV** | Non-adjusted | 8.827 | 8.610, 9.044 | 8.541 | 8.294, 8.787 | 0.087 |
|  | Adjusted | 8.875 | 8.633, 9.118 | 8.517 | 8.253, 8.781 | 0.059 |
| **%GAL3^+^ AEV** | Non-adjusted | 2.973 | 2.768, 3.178 | 2.669 | 2.436, 2.902 | 0.055 |
|  | Adjusted | 2.936 | 2.710, 3.163 | 2.646 | 2.399, 2.893 | 0.100 |
| Abbreviations: EV = extracellular vesicle; CU = cognitively unimpaired; MCI = mild cognitive impairment; EMM = estimated marginal mean; CI = confidence interval; MEV = microglial EV; AEV = astrocytic EV; GAL3 = galectin-3  *: statistically significant as determined by p<0.05 from likelihood ratio tests | | | | | | |

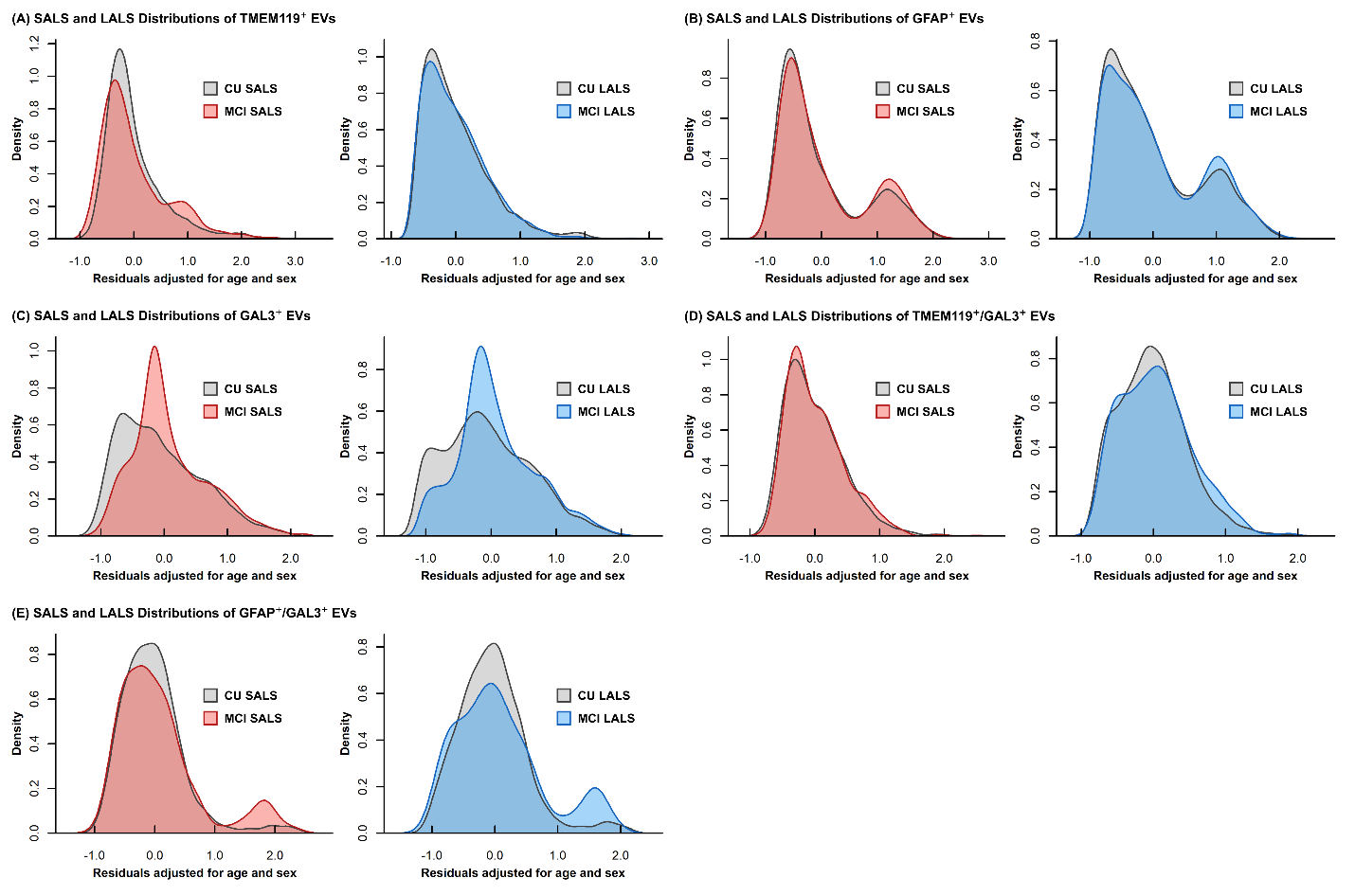

**Figure S2.** **Light scatter distributions do not differ significantly between participants with CU or MCI.** Distribution curves comparing age- and sex-adjusted SALS and LALS between cognitive groups for (A) microglial EVs, (B) astrocytic EVs, (C) GAL3^+^ EVs, (D) microglial EVs containing GAL3, and (E) astrocytic EVs containing GAL3. No significant differences were observed after applying Kolmogorov-Smirnov tests to the age- and sex-adjusted residuals shown. SALS = short-angle light scatter; LALS = long-angle light scatter; EVs = extracellular vesicles; TMEM119 = transmembrane protein 119; GFAP = glial fibrillary acidic protein; GAL3 = galectin-3; CU = cognitively unimpaired; MCI = mild cognitive impairment.

| **Table S3.** Estimated marginal means of EV light scatter medians between cognitive groups for gamma generalized linear models with log link functions, after sex/age adjustments. | | | | | | |
| --- | --- | --- | --- | --- | --- | --- |
| **EV type** | | **CU** |  | **MCI** |  | **p value** |
|  |  | EMM | 95% CI | EMM | 95% CI |  |
| **MEV** | SALS | 2.987 | 2.850, 3.130 | 3.020 | 2.870, 3.177 | 0.759 |
|  | LALS | 3.815 | 3.743, 3.887 | 3.828 | 3.750, 3.907 | 0.807 |
| **AEV** | SALS | 3.196 | 3.041, 3.359 | 3.227 | 3.057, 3.407 | 0.797 |
|  | LALS | 4.064 | 3.929, 4.204 | 4.086 | 3.938, 4.239 | 0.835 |
| **GAL3^+^ EV** | SALS | 3.192 | 3.059, 3.326 | 3.352 | 3.207, 3.497 | 0.122 |
|  | LALS | 4.105 | 3.977, 4.233 | 4.237 | 4.098, 4.376 | 0.182 |
| **GAL3^+^ MEV** | SALS | 3.118 | 3.012, 3.223 | 3.328 | 3.213, 3.443 | 0.012* |
|  | LALS | 4.017 | 3.921, 4.113 | 4.218 | 4.113, 4.322 | 0.008* |
| **GAL3^+^ AEV** | SALS | 3.322 | 3.166, 3.486 | 3.514 | 3.334, 3.703 | 0.133 |
|  | LALS | 4.197 | 4.045, 4.355 | 4.392 | 4.219, 4.573 | 0.112 |
| Abbreviations: EV = extracellular vesicle; CU = cognitively unimpaired; MCI = mild cognitive impairment; EMM = estimated marginal mean; CI = confidence interval; MEV = microglial EV; AEV = astrocytic EV; GAL3 = galectin-3, SALS = short-angle light scatter; LALS = long-angle light scatter  *: statistically significant as determined by p<0.05 from likelihood ratio tests | | | | | | |

| **Table S4.** Two-sided Kolmogorov-Smirnov test results between CU and MCI participants for age- and sex-adjusted EV light scatter ECDFs labelled for cell-specific markers and GAL3. | | | |
| --- | --- | --- | --- |
| **EV type** | **Light Scatter** | **KS statistic** | **p value** |
| **MEV** | SALS | 0.0753 | 0.4086 |
|  | LALS | 0.019 | 0.9107 |
| **AEV** | SALS | 0.0346 | 0.8117 |
|  | LALS | 0.0325 | 0.8357 |
| **GAL3^+^ EV** | SALS | 0.1780 | 0.1152 |
|  | LALS | 0.1444 | 0.1746 |
| **GAL3^+^ MEV** | SALS | 0.0395 | 0.9130 |
|  | LALS | 0.0499 | 0.7833 |
| **GAL3^+^ AEV** | SALS | 0.0739 | 0.8933 |
|  | LALS | 0.1131 | 0.7774 |
| Abbreviations: CU = cognitively unimpaired; MCI = mild cognitive impairment; EV = extracellular vesicle; ECDF = empirical cumulative distribution function; GAL3 = galectin-3; KS = Kolmogorov-Smirnov test; MEV = microglial EV; AEV = astrocytic EV; SALS = short-angle light scatter; LALS = long-angle light scatter | | | |

| **Table S5.** Comparison of all logistic regression models trained on combinations of circulating GAL3^+^ glial EV metrics | | | | | | |
| --- | --- | --- | --- | --- | --- | --- |
| **Model Predictors ^(a)^** | | **df** | **ROC-AUC** | **χ^2 (b)^** | **AICc ^(c)^** | **Brier Score** |
| Age and sex only | | 2 | 0.7796 | 11.83 | 69.75 | 0.1950 |
| GAL3^+^ MEV SALS Median | | 3 | 0.8266 | 18.69 | 65.13 | 0.1732 |
| GAL3^+^ AEV SALS Median | | 3 | 0.8038 | 14.29 | 69.53 | 0.1859 |
| GAL3^+^ MEVs/µl | Without SALS median | 3 | 0.8508 | 19.51 | 64.31 | 0.1631 |
|  | With SALS median | 4 | 0.8441 | 21.78 | 64.37 | 0.1579 |
| %GAL3^+^ MEVs | Without SALS median | 3 | 0.8320 | 16.53 | 67.29 | 0.1740 |
|  | With SALS median | 4 | 0.8306 | 19.28 | 66.87 | 0.1706 |
| GAL3^+^ AEVs/µl | Without SALS median | 3 | 0.8306 | 17.88 | 65.94 | 0.1741 |
|  | With SALS median | 4 | 0.8481 | 19.37 | 66.79 | 0.1660 |
| %GAL3^+^ AEVs | Without SALS median | 3 | 0.8199 | 16.11 | 67.71 | 0.1789 |
|  | With SALS median | 4 | 0.8347 | 17.15 | 69.00 | 0.1741 |
| GAL3^+^ MEVs/µl  *and* GAL3^+^ AEVs/µl | Without SALS medians | 4 | 0.8642 | 20.68 | 65.47 | 0.1611 |
|  | With SALS medians | 6 | 0.8750 | 25.55 | 65.55 | 0.1467 |
| %GAL3^+^ MEVs  *and* %GAL3^+^ AEVs | Without SALS medians | 4 | 0.8414 | 17.56 | 68.60 | 0.1698 |
|  | With SALS medians | 6 | 0.8575 | 22.77 | 68.33 | 0.1569 |
| Abbreviations: EV = extracellular vesicles; df = degrees of freedom, ROC-AUC = receiver operating characteristic-area under the curve; AICc = corrected Akaike information criterion; MEV = microglial EVs; AEV = astrocytic EVs; GAL3 = galectin-3; SALS = short-angle light scatter  (a): All models include age and sex as a predictors.  (b): Likelihood ratio relative to intercept-only logistic regression determined by Chi-square | | | | | | |
